# The implantation effect predicts response to deep brain stimulation in epilepsy

**DOI:** 10.64898/2026.12.29.26369962

**Authors:** Aaron E.L Warren, Linda J. Dalic, Michael Ginevra, Kristian Bulluss, John D. Rolston, John S. Archer

**Author notes:** **Contact information:** Aaron E.L. Warren, Melbourne Brain Centre, 245 Burgundy Street, Heidelberg, VIC, 3084, Australia. **Author emails:** Linda J. Dalic, Michael Ginevra, Kristian Bulluss, John D. Rolston, John S. Archer.

## Abstract

Seizures often decrease after deep brain stimulation (DBS) electrode implantation, before stimulation begins. We tested whether this implantation effect depends on electrode location and predicts stimulation outcomes in a randomized trial of centromedian thalamic DBS for Lennox-Gastaut syndrome (n=19). Seizures fell by a median of 22% during 3 months without stimulation. This reduction persisted during the randomized phase only when stimulation was on. Trajectories through the ventral lateral posterior nucleus, anterolateral to the centromedian target, showed greater implantation effects and predicted responders to stimulation in cross-validation (AUC=0.80). The implantation effect may be an early, location-specific marker of DBS response.

## INTRODUCTION

Clinical improvement can follow implantation of deep brain stimulation (DBS) electrodes, before stimulation is activated.^1^ This implantation effect, also termed the microlesion, insertion, or “stun” effect, can be striking in thalamic DBS for epilepsy, where patients have remained seizure-free for months or years without chronic stimulation.^2,3^ It is generally treated as a confound in DBS trials, which include an unstimulated postoperative period to separate implantation-related improvement from stimulation effects.^4,5^

The implantation effect may be a nonspecific, transient consequence of surgery, or may reflect the therapeutic potential of the implanted location. If location-specific, it could indicate whether an electrode is well positioned to engage a therapeutic circuit. This would be valuable in epilepsy, where DBS response may take a year or more to establish. The initial unstimulated phase of epilepsy DBS trials provides a rare opportunity to study this relationship, as stimulation is usually initiated soon after surgery in clinical practice.

We investigated the implantation effect in patients with Lennox-Gastaut syndrome (LGS) undergoing thalamic DBS.^5^ Specifically, we examined whether early seizure reduction varied with electrode location and predicted subsequent response to stimulation.

## METHODS

### Patients and study design

We studied 19 patients with LGS (13 female; mean age 25 years) who participated in ESTEL, a randomized trial of bilateral, duty-cycled DBS of the thalamic centromedian nucleus (CM) at Austin Health, Melbourne.^5^ ESTEL comprised four 3-month phases: baseline, post-implantation observation with stimulation off, blinded randomization to active (n=10) or sham (n=9) stimulation, and open-label stimulation in all patients. This design allowed us to isolate the implantation effect after surgery, assess whether it persisted with or without stimulation during the blinded phase, and determine whether early seizure reduction predicted subsequent DBS response. The study was approved by the Austin Health Human Research Ethics Committee (HREC/16/Austin/139; ACTRN12621001233819), with informed consent from parents or guardians.

### Clinical outcomes

Outcomes were percentage reductions from baseline in mean monthly seizure counts, recorded in diaries.^5^ The implantation effect was the reduction during the 3 months after surgery, with stimulation off. Stimulation response was measured during participants’ first 3 months of receiving stimulation (months 4-6 in the active group, 7-9 in the sham group). Responders had ≥50% reduction. To test whether the implantation effect persisted with or without stimulation, we correlated it with seizure reduction during the randomized phase (months 4-6) in each group and compared the two by permuting group labels. Persistence without stimulation would be reflected by a positive correlation in the sham group.

### Spatial mapping of implantation and stimulation effects

To test whether the implantation effect and stimulation response involved overlapping thalamic locations, we mapped each voxel-wise. Electrodes (Medtronic 3389) were localized from postoperative CT and preoperative MRI in MNI space using Lead-DBS.^6^ Left-sided electrodes were flipped to the right, yielding 38 electrodes in one hemisphere.

For the implantation map, we measured the distance from each thalamic voxel to each electrode’s shaft, including the insulated segment above the contacts. At each voxel, we correlated proximity with the implantation effect across electrodes. Positive values indicate greater implantation effects when electrodes passed closer to the voxel. Given that the extent of tissue affected by the implantation effect is unknown, we mapped voxels within 3 mm of at least four electrodes. As sensitivity analyses, we used 2- and 5-mm thresholds and calculated implantation maps from each of months 1-3 individually.

For the stimulation map, we calculated the correlation between stimulation response and electric field strength at each voxel reached by at least four fields above 100 V/m. Fields were modeled at the settings used during that period (145 Hz, 90 μs, ∼2.5 V) using FieldTrip/SimBio in Lead-DBS.^6^ Map agreement was the correlation across shared voxels.

### Predicting outcomes from the implantation map

Using leave-one-out cross-validation, we rebuilt the implantation map from the other 18 patients and scored each left-out patient as the mean map value within 3 mm of their electrodes in the thalamus. We correlated these scores with the implantation effect and with stimulation response (percentage seizure reduction) and assessed ≥50% responder classification using the area under the receiver operating characteristic curve (AUC).

### Statistical analyses

Tests were two-sided (α=0.05). All correlations were Spearman. Map agreement and leave-one-out predictions were tested using 10,000 permutations, shuffling paired implantation and stimulation outcomes across patients while keeping electrode locations and electric fields fixed. Both maps and predictions were recalculated for each permutation. The five tests in the primary analysis were corrected for false discovery rate using the Benjamini-Hochberg procedure (p_FDR_). These were the between-group comparison of correlations, map agreement, and the three leave-one-out predictions from the implantation map. Sensitivity analyses are reported uncorrected (p).

## RESULTS

The median implantation effect was a 22% seizure reduction during the first 3 months after surgery (IQR 17-39; mean 27%; monthly means 30%, 28%, and 22%). The median stimulation response was 35% (IQR 22-56; mean 39%; 7/19 with ≥50% reduction; **Figure 1**). The implantation effect showed a positive correlation with seizure reduction during the randomized phase in the active group (rho=0.70) but not in the sham group (rho=-0.35, between-group difference p_FDR_=0.041), suggesting benefit continued only with stimulation.

**Figure 1.**
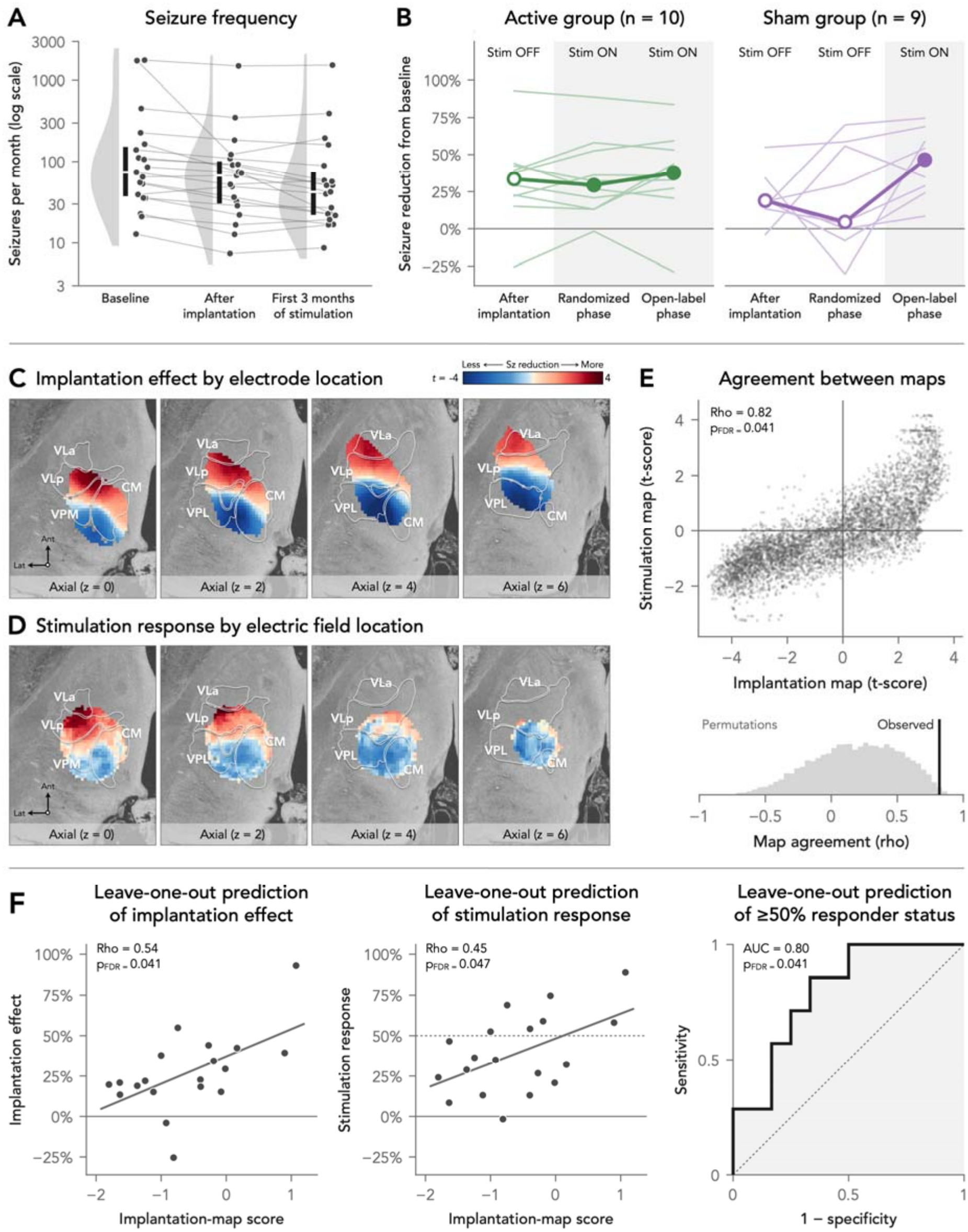
The implantation effect predicts stimulation response. (A) Seizures per month at baseline, after implantation (months 1-3, stimulation off), and during the first 3 months of stimulation. Dots are patients (n=19), joined by lines. Gray shading shows the distribution, black bars the interquartile range, and white marks the median. (B) Seizure reduction from baseline by trial phase in the active and sham groups. Thin lines are patients and thick lines are group medians. (C) Implantation map and (D) stimulation map on axial slices of the thalamus (z in mm, MNI 2009b space), with nuclei outlined from the FOCUS atlas (https://www.focusatlas.org). Colors show t-scores. Red indicates greater seizure reduction when electrodes passed closer to the voxel (C) or when the electric field at the voxel was stronger (D). (E) Agreement between maps. Each dot is a voxel shared by both maps. The histogram shows map agreement in 10,000 permutations and the vertical line shows the observed value. (F) Leave-one-out predictions from the implantation map. Implantation-map scores are plotted against the implantation effect (left) and stimulation response (middle), where the dashed line marks 50% reduction. Solid lines are least-squares fits. The receiver operating characteristic curve (right) shows classification of responders, and the dashed diagonal indicates chance. Ant = anterior; AUC = area under the curve; CM = centromedian nucleus; Lat = lateral; p_FDR_ = false discovery rate-corrected p value; Stim = stimulation; Sz = seizure; VLa = ventral lateral anterior nucleus; VLp = ventral lateral posterior nucleus; VPL = ventral posterolateral nucleus; VPM = ventral posteromedial nucleus.

The implantation effect depended on electrode location (**Figure 1**). It was greater when electrodes passed through anterior and ventral thalamic regions, particularly the ventral part of the ventral lateral posterior nucleus (VLp) and anteroventral CM, and smaller with posterior and dorsal trajectories through the ventral posterolateral nucleus (VPL) and posterolateral CM. The stimulation map showed a similar pattern, with greater stimulation response when electric fields involved ventral VLp (rho=0.82 between maps, p_FDR_=0.041).

In left-out patients, implantation-map scores correlated with the implantation effect (rho=0.54, p_FDR_=0.041). These scores also predicted ≥50% responder status (AUC=0.80, p_FDR_=0.041) and stimulation response measured continuously (rho=0.45, p_FDR_=0.047). Maps built from individual months predicted no better (AUC=0.75-0.79; rho=0.37-0.41; highest for month 2). With 2-mm and 5-mm thresholds for the implantation map, prediction of responder status remained significant (AUC=0.79 and 0.81; p=0.041 and 0.022) but the correlation with stimulation response did not (rho=0.42 and 0.44; p=0.067 and 0.051).

## DISCUSSION

These findings suggest that the implantation effect is location-specific. It varied with electrode location, and its spatial distribution predicted subsequent stimulation response in left-out patients. Thus, postoperative seizure reduction, usually treated as a confound in DBS trials,^4,5^ may be an early marker of therapeutically favorable electrode locations.

Greater seizure reduction after implantation was associated with greater reduction during active, but not sham, stimulation, suggesting stimulation may sustain an early benefit that otherwise wanes. Similarly, after SEEG-guided radiofrequency thermocoagulation, seizure freedom declines over time, but in patients who then undergo resection, an early response predicts a better outcome.^7^ Seizure remission has also been reported after intracranial monitoring alone.^8,9^ Together, these observations suggest that intracranial procedures can alter seizure activity, potentially in a location-dependent manner. In theory, such effects could mask an EZ by transiently suppressing seizures during intracranial monitoring, or bias DBS target selection by altering thalamic activity recorded during pre-DBS SEEG.

Both implantation and stimulation maps linked seizure reduction to the ventral VLp, anterolateral to the intended CM target, consistent with our earlier analysis of this cohort.^10^ This region approximates the ventral intermediate nucleus and receives the dentatorubrothalamic tract, a target of DBS and thalamotomy for essential tremor. Historical reports of dentate nucleus stimulation suggest that targeting this circuit may reduce generalized seizures,^11^ and extensive experience with stimulating and ablating this region in tremor provides a foundation for potential further exploration in LGS.

The mechanism of the implantation effect remains unknown. Peri-lead edema generally resolves over weeks, whereas the effect lasted at least 3 months here and longer in other reports.^2,3^ The glial reaction around implanted electrodes is more persistent,^1^ and anti-inflammatory drugs attenuated the implantation effect in DBS for depression.^12^ However, depth electrodes in the rat amygdala transiently lowered the local seizure threshold,^13^ while subdural implantations increased susceptibility to kainate-induced seizures in juvenile mice,^14^ suggesting that the direction of the effect may depend on species, age, target anatomy (including susceptibility to kindling), electrode dimensions relative to target size, or other factors. High-frequency stimulation, as used here, is thought to act like an “informational lesion”,^15^ which could explain why implantation and stimulation effects involved similar locations. If so, the implantation effect may not predict response to low-frequency (6-10 Hz) CM stimulation, which has also been reported to reduce seizures.^16^

Several alternative explanations warrant consideration. First, regression to the mean or caregiver diary-keeping habits could produce correlated seizure reductions across trial phases. However, these factors alone would not readily explain the association between electrode location and outcome in left-out patients. Second, implantation may affect structures beyond the thalamus, including tissue along the lead trajectory and at the entry site. CM-DBS leads commonly enter via the middle frontal gyrus,^17^ a region implicated in epileptic activity in LGS.^18^ However, the similar pattern of the stimulation response map supports a thalamic contribution. Finally, anesthetic choice may influence postoperative seizure occurrence,^19^ and tissue responses to implantation likely vary with lead model and material.^20^ These factors were standardized in our cohort but may add variability when combining data across centers or extending these findings to other devices.

## Data Availability

De-identified data supporting the findings of this study will be made available upon reasonable request, subject to approval by the study investigators and execution of an appropriate data-sharing agreement.

